# Examining Light Sensitivity and ADHD Symptomatology

**DOI:** 10.64898/2026.12.04.26369699

**Authors:** Savannah Mancebo Bodden, Michael Petrovski, Joseph FX DeSouza

## Abstract

This study aims to investigate the role of self-reported light sensitivity and ADHD symptoms in attentional performance. Observations were collected from 97 adult participants from the general population, and analysis was conducted on n = 77 observations after exclusions. The experiment consisted of a modified Sustained Attention to Response Task (SART), in which each participant completes 4 blocks of an identical task, differing only on the lighting manipulations (Brightness: Full or Dim; Colour: Warm or Cool). The results of present study remain largely exploratory due to limited sample size, but group differences were in the expected direction, with ADHD group showing lower perceptual sensitivity scores ([d’]; estimated difference = −0.43, 95% CI [−0.87, 0.02], F (1, 74) = 3.62, p = .061) with more variable responding (Standard Deviation of Reaction Time [SDRT]: +25 ms, 95% CI [−1, 51], F (1, 74) = 3.62, p = .061). The present findings also show a shift toward slower more accurate responding in the Full brightness condition, potentially indicating a speed-accuracy trade-off related to brightness. In all, the present work presents preliminary findings of a novel-attention study in the general population and contributes to limited body of work that examines light sensitivity as it relates to ADHD symptomatology.

---

Attention-Deficit/Hyperactivity Disorder (ADHD) is a neurodevelopmental disorder that the DSM-V-TR describes as “a persistent pattern of inattention and/or hyperactivity-impulsivity that interferes with functioning or development,” (American Psychiatric Association [APA], 2022). Symptoms of inattention non-exhaustively include wandering off task, difficulty sustaining focus and disorganization that cannot be attributed to defiance or lack of comprehension of expected responsibilities (APA, 2022). Symptoms of hyperactivity refer to excessive motor activity, fidgeting, or talkativeness, and in adults this can manifest as a marked restlessness noticeable to others (APA, 2022). Impulsive symptoms such as social intrusiveness (i.e., interrupting others) or hastily making important decisions without adequate planning (i.e., taking a job without adequate information) may reflect a desire for immediate reward or the inability to delay gratification (APA, 2022). ADHD begins in childhood and thus cannot be diagnosed in the absence of symptoms and impairments that began prior to the age of 12 (APA, 2022). In addition, symptoms must be present in a variety of settings (i.e., not only prevalent at work/school), and may vary depending on each settings context (i.e., symptoms may be minimal when individual is engaged activities of interest, or with consistent external stimulation).

Photophobia describes the symptom of sensitivity or pain in response to light (Barry & Denniston, 2017) and will henceforth be referred to as *light-sensitivity* for ease of understanding. Light sensitivity can be measured through ophthalmological questionnaires such as the Visual Light Sensitivity Questionnaire-8 (VLSQ-8; (Verriotto et al., 2017), but is often collected as a simple self-report question. Light sensitivity has been reported in a variety of neuro-ophthalmic disorders and most forms of migraine (Digre & Brennan, 2012; Doukhi et al., 2026). Interestingly, it also represents a feature of the atypical sensory sensitivity characteristic of autism-spectrum disorder (ASD), whose symptoms often overlap with those of ADHD (Bijlenga et al., 2017). When evaluating its role in both ADHD and ASD, it has been suggested that atypical sensory sensitivity may reflect key features of both disorders, even when controlling for the presence of autism symptoms (Bijlenga et al., 2017), providing further rationale for investigating the role of sensory processing in ADHD symptomatology. Furthermore, in a systematic review and meta-analysis conducted by Jurek et al., (2025), findings suggest that those with ADHD are more likely to experience atypical sensory processing patterns, namely increased sensory sensitivity, sensory avoidance, sensory seeking and low sensory registration. These findings stress the importance of evaluating sensory processing differences in the assessment and treatment of individuals with ADHD and offers preliminary evidence to suggest that the role of sensory processing may play a larger role in ADHD symptomatology than originally thought.

Indeed, studies have found evidence to suggest that sensory processing sensitivity (SPS) is positively correlated with both inattentive and hyperactive symptoms, especially among younger individuals, (Panagiotidi et al., 2020). In addition, neuroimaging studies have demonstrated a positive correlation between SPS traits and functional connectivity between the rostral hippocampus (rHPC) and the inferior parietal lobule (IPL), regions that are both thought to play important roles in multisensory integration, namely in the effective integration of visual and sensory input (Acevedo et al., 2018; Zhou et al., 2025). This increased connectivity in the rHPC-IPL pathway may amplify sensory processing leading to increased sensitivity to irrelevant environmental stimuli and attentional deficits. Additionally, it has been suggested that individuals with ADHD show increased resting-state brain activity in regions such as the primary visual cortex (VI) and the primary somatosensory cortex ([SI]; (Tian et al., 2008). The observed differences listed above between the ADHD and control groups on both behavioural and neurophysiological measures offer support for various sensory-related theories of ADHD symptomatology.

Two sensory-based hypotheses of ADHD symptomatology are of particular interest to the present work: the default-mode interference hypothesis (Sonuga-Barke & Castellanos, 2007), and sensory gating theories (Micoulaud-Franchi et al., 2019). The default mode network is a proposed network of brain structures that are particularly active during resting states, and its activation is largely considered antagonistic to goal-directed activity, (Fox et al., 2005; Sonuga-Barke & Castellanos, 2007). According to the default-mode interference hypothesis, those with ADHD may struggle to effectively transition from baseline default-mode activation (‘active rest’; comparable to daydreaming) to an active processing mode characteristic of goal directed activity, leading to observable deficits in sustained attention. The observed differences can further be examined from a sensory gating framework, which suggests that those with ADHD struggle to effectively ‘gate’ responses to irrelevant stimuli (a facet of pre-attentive function), leading to characteristic ADHD symptomatology such as inattention (Micoulaud-Franchi et al., 2019). These frameworks offer insight into the mechanisms that may differentially influence those with ADHD, leading to symptoms such as inability to inhibit distractions and associated sensory-overwhelm in response to environmental stimuli.

Within the limited body of literature on the topic, it has been proposed that individuals with ADHD may be disproportionately affected by light sensitivity. For example, in an online survey (N = 494), self-reported photophobia was present in 69% of respondents with ADHD, and only 28% of participants without (Kooij & Bijlenga, 2014). The authors suggest that this finding is an important and relevant consideration to make when discussing ADHD and related disorders. Given that dopamine and melatonin are related to both ADHD and circadian rhythm disturbances, and that those with ADHD are far more likely to have a delayed sleep phase (Bijlenga et al., 2013), the light sensitivity conversation presents an interesting examination of the disorder’s pathology, far beyond the effect light sensitivity has on attentional performance.

Building upon prior studies that suggest those with ADHD may present with increased sensitivity to blue, bright and flickering lights (Alizadeh et al., 2023; Kooij & Bijlenga, 2014), Bagheri et al. (2024) examined attentional performance, electroencephalogram (EEG) findings, and comfort ratings of individuals with ADHD compared to controls when exposed to different lighting and auditory conditions. The key neurophysiological finding appears in the noisy and light-flickering conditions, in which the alpha-theta ratio increased in non-ADHD participants, but showed no meaningful change among ADHD participants (Bagheri et al., 2024). The authors suggest that this observable change in alpha-theta ratio among controls could indicate a self-regulatory response to amplify information segregation in response to the environmental distractions; a mechanism that may be absent among ADHD participants.

In tandem, the findings and proposed hypotheses provide further evidence to suggest that sensory processing may play a larger more central role in ADHD symptom manifestation. The present study aims to contribute to a limited body of research examining the role of light sensitivity and ADHD symptoms, offering a novel, feasible study design that can begin to address this research gap in a non-clinical population.

## Materials and Methods

### Participants

A total of N = 97 participants completed this study, with a mean age of 20.3 years. Of this sample, n = 47 were assigned to ADHD group based on ASRS scores, and n = 50 were assigned to the control group. In the ADHD group, there were n = 42 (89%) females, and n = 5 (11%) males. The control group was made up of n = 42 (84%) females and n = 8 (16%) males. Of the full sample, those n = 22 (47%) ADHD participants self-reported light sensitivity, while only n = 9 (18%) of the control group did. Prior to data analysis, n = 20 participants were excluded from the sample to be analyzed due to <100ms reaction time, which indicated predictive responding rather than a genuine response time. After excluding these participants, the new sample of N = 77 was made up of n = 38 ADHD participants, and n = 39 control participants. The ADHD group was comprised of n = 33 (87%) females, and n = 5 (13%) males. The control group was comprised of n = 32 (82%) females, and n = 7 (18%) males. Of these participants, n = 17 (45%) of ADHD participants self-reported light sensitivity, compared to n = 8 (21%) of control group participants (Table 1).

Of the ADHD sample, n = 19 (50%) participants were combined subtype, n = 18 (47%) were inattentive, and only n = 1 (2.6%) participant was hyperactive subtype. Additionally, only n = 3 ADHD participants reported taking ADHD medication.

Majority of the participants were obtained through the Undergraduate Research Participant Pool (URPP) through York University. URPP participants were compensated for their participation with 2 URPP credits. The single Hyperactive participant was excluded from analysis to avoid confounding results that could arise with a group of n = 1.

### Apparatus and Stimuli

Stimuli were displayed on a built-in LED iMac monitor (Apple Inc., Cupertino, CA, USA; 1680 × 1050 pixels). Brightness was manipulated through adjusting the monitor brightness of the screen in which participants took the test. It was manipulated within subjects, such that all participants were exposed to the same lighting conditions. There were two levels of brightness: Full (100% monitor brightness) and Dim (∼25% monitor brightness).

The temperature of the light was also manipulated within subjects. For ease of understanding, the temperature of the light will henceforth be referred to as *colour.* There are two levels of lighting colour: Warm (∼3200K), and Cool (∼6500K).

The two independent variables above were combined to create 4 different conditions: Full, Warm (FW); Full, Cool (FC); Dim, Warm (DW); and Dim, Cool (DC).

CV measures how a participants reaction time fluctuates throughout the experiment and is calculated as the SDRT divided by the mean RT per block.

Commission errors are failures to withhold a response to the target “3”, and reflect a participant’s level of task disengagement.

Participants then completed a modified SART designed in Matlab (R2010a, MathWorks).

### Procedure

Participants were asked to come in-person to a lab to complete the experiment. They were first asked to sign consent forms, before completing a demographics questionnaire, followed by the Adult ADHD Self-Report Scale (ASRS). The ASRS scores were used to divide participants into either the ADHD or control group, and to assign each ADHD participant with 1 of 3 ADHD subtypes: Inattentive (I); Combined (C); Hyperactive (H). The ASRS was chosen for ADHD group assignment due to its well-documented structural and external validity, making it a reliable choice when examining ADHD symptoms in the general population (Reuter et al., 2006).

Participants were then instructed to complete the experiment on a desktop computer (Apple Inc., Cupertino, CA, USA; 1680 × 1050 pixels). The instructions for the task were printed on the screen, and participants were encouraged to ask the researcher for clarification if any were unclear. The instructions were presented on a white screen with black writing, with the monitor at full brightness.

Participants are instructed to view the experiment on a computer screen, in which digit 1-9 will appear on the screen before it is quickly masked with a blocker. The blocker appears black, and changes to green (when the participant is correct) or red (when the participant is incorrect) They are instructed to press the spacebar every time a number appears, *except* for when the number is a three (3). The task consists of four different identical blocks, each with one of the lighting conditions. Each block begins with a 1–2-minute practice block of 18 trials serving as an acclimation period to the lighting condition of the upcoming trial block, as well as to familiarize participants with the task. The order in which the conditions appear is randomized per participant to mitigate practice and order effects of the lighting conditions. Each ‘real’ block with 225 total trials (200 go, 25 no-go) takes ∼5 minutes. The entirety of the test is approximately 30 minutes long.

### Outcome Measures

This test measured performance on a modified Sustained Attention to Response Task (SART) through a variety of outcomes obtained from participant data. The outcomes measured are as follows: Reaction Time (RT) per block in milliseconds (ms); D prime (D’) per block; commission errors; standard deviation of reaction time (SDRT); Coefficient of Variation (CV). D’ is a Signal Detection Theory metric that reflects a participant’s ability to accurately discern between targets (‘no-go trials’; digit 3) and non-targets (‘go trials’; digits 1-2, 4-9) (Lynn & Barrett, 2014; Robertson et al., 1997). It is calculated as the z-score of the participants hit-rate (the probability of responding yes to correct stimuli) minus the z-score of the participants false alarm rate (the probability of hitting yes to incorrect stimuli).

### Statistical Analyses

Participant performance on the modified SART was analyzed with linear mixed-effects models using lme4 (Bates et al., 2015), and lmerTest (Kuznetsova et al., 2017) in R Studio (Version 4.5.1, R Foundation for Statistical Computing, Vienna, Austria). A separate model was fit for each of the five outcomes, with sex as a covariate and a random intercept for participant.

**Figure 1.**
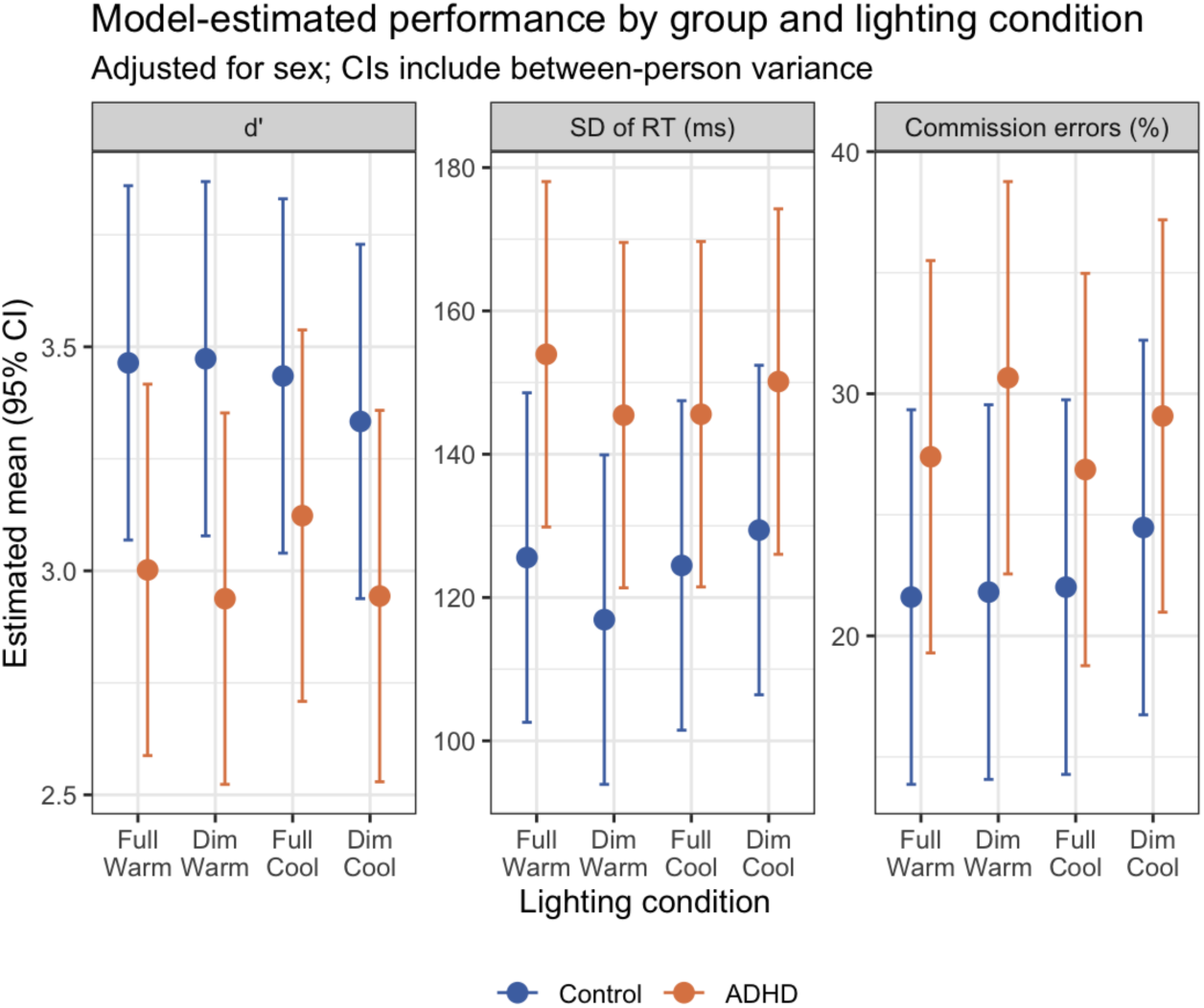
Model-estimated performance by group and lighting condition; (adjusted for sex; confidence intervals (CI’s) include between-person variance; shows (from left to right) model-estimated performance differences in d’, standard deviation of reaction time (SD of RT) and commission errors (%) between ADHD and control groups.

**Figure 2.**
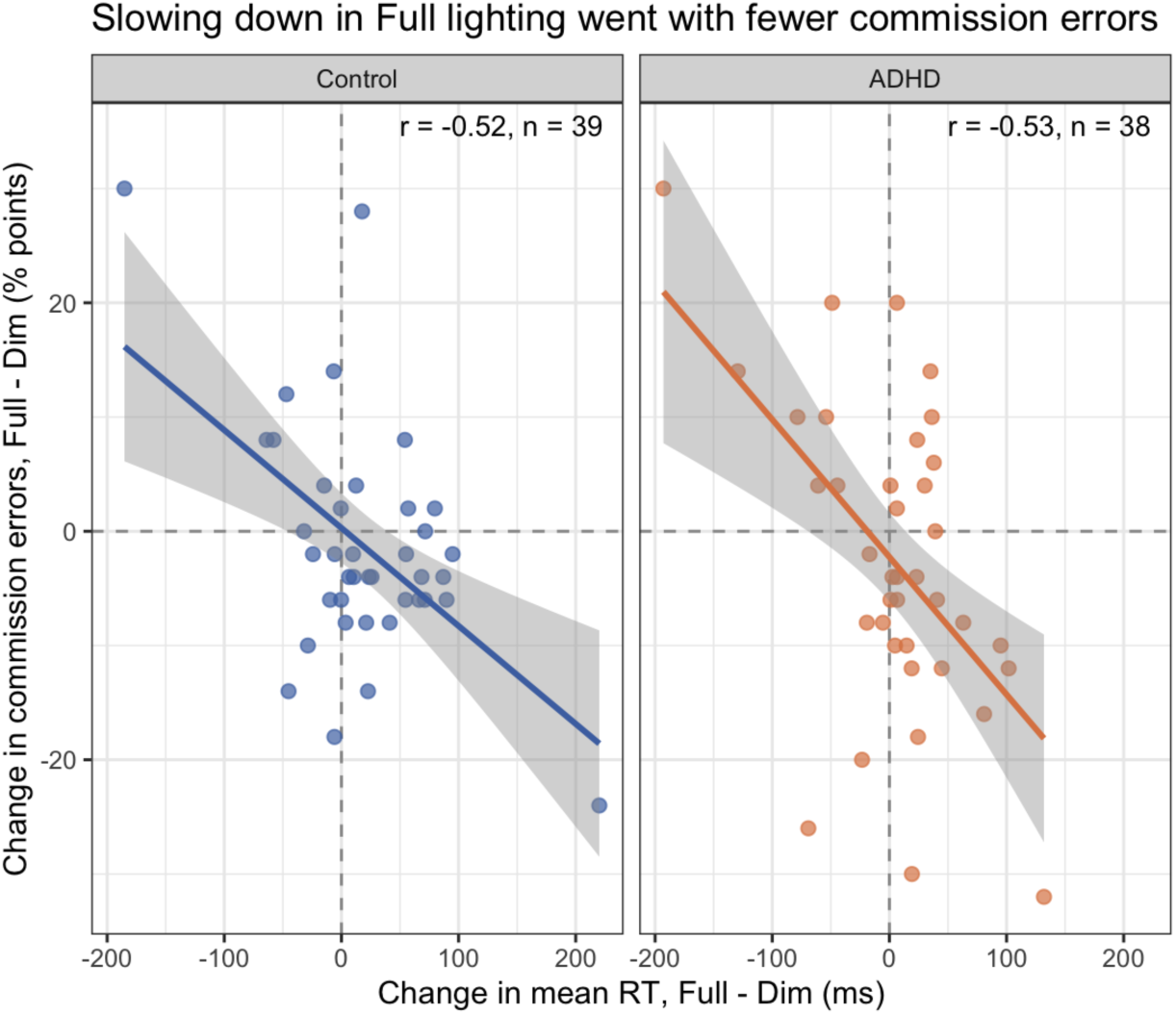
Slowing of reaction time in Full lighting conditions accompanied by fewer commission errors; proposed ‘speed-accuracy trade-off’

**Table 1:** Participant Demographics.

| **Characteristic** | **Overall** N = 77<sup>*1*</sup> | **Control** N = 39<sup>*1*</sup> | **ADHD** N = 38<sup>*1*</sup> |
|---|---|---|---|
| Sex |  |  |  |
| Female | 65 (84%) | 32 (82%) | 33 (87%) |
| Male | 12 (16%) | 7 (18%) | 5 (13%) |
| ADHD presentation |  |  |  |
| Inattentive | 18 (47%) | 0 (NA%) | 18 (47%) |
| Combined | 19 (50%) | 0 (NA%) | 19 (50%) |
| Hyperactive-impulsive | 1 (2.6%) | 0 (NA%) | 1 (2.6%) |
| Light sensitive | 25 (32%) | 8 (21%) | 17 (45%) |
| Mean RT (ms) | 194.47 (67.55) | 187.08 (57.70) | 202.06 (76.40) |
| Commission errors (%) | 29.45 (19.35) | 26.21 (19.58) | 32.79 (18.77) |
| d′ | 3.00 (1.02) | 3.22 (0.97) | 2.77 (1.03) |
| SD of RT (ms) | 148.17 (58.93) | 135.18 (49.26) | 161.52 (65.43) |
| CV of RT | 0.86 (0.35) | 0.82 (0.34) | 0.89 (0.36) |

<sup>*1*</sup>n (%); Mean (SD)

## Results

### ADHD vs Control

These groups did not differ statistically on any outcome. The largest difference between groups was for d’, which was 0.44 lower in the ADHD group (F (1,73) = 3.41, p = .069; approx. d = 0.40). The standard deviation of reaction time (ADHD group 23ms higher; p = .096) and commission errors (ADHD group slightly higher) also differed slightly between groups, while mean reaction times and CV scores showed minimal differences.

No interactions were statistically significant for any outcome, so the group differences cannot solely be attributed to the manipulation of the lighting conditions.

### Brightness

The only outcome that appeared to be significantly affected by brightness manipulations was CV, which was lower (indicating less variable responding) in the Full condition than the Dim condition, F (1,225) = 4.59, p = .033. The Full-Dim difference was -0.034 [-0.115, 0.047] for Warm, and -0.091 [-0.172, -0.010] for Cool. Mean RT was approximately 11 ms slower in the Full conditions (F (1, 225) = 3.42, p = .066). Brightness did not show any significant effects on d’, commission errors, or SD of RT. These results suggest a possible speed-accuracy trade off (slower but more accurate) in the Full conditions, however any findings related to this speed-accuracy trade-off are solely exploratory (Figure 2).

### Colour

Colour had no statistically significant effect on any outcome (all p> = .59). The brightness x colour interaction revealed SDRT approaching significance with F (1,225) = 3.50, p = 0.063, where the Full-Dim difference was +8.6 ms for Warm conditions, and -4.8ms for Cool conditions. This finding suggests a trend that would be expected to continue with increased sample size, in which the standard deviation of the participants reaction time increases (varies more) across brightness levels in warm conditions, and decreases in cool conditions.

### Sex

Males had higher d’ overall by ∼0.64 (F (1,73) = 4.24, p = .043), and displayed similar patterns for commission errors (p = .055), SDRT (p = .058) and CV (p = .085), but not for mean RT. These findings did not persist after Holm correction however and given the limited male participant population (n = 12), these findings are exploratory at best.

## Discussion

The present study investigated the effect of self-reported light sensitivity on attentional performance in a sample of young adults from the general population. Group differences of all five outcomes examined remained statistically insignificant yet provide valuable information on the prevalence of self-reported light sensitivity in those with ADHD symptoms. Exploratory analysis revealed that participant performance was in line with expected values from previous ADHD literature regarding d’ and RT variability (Castellanos et al., 2005; Castellanos & Tannock, 2002; Huang-Pollock et al., 2012; Kofler et al., 2013; Leth-Steensen et al., 2000), and begin to illustrate a speed-accuracy trade-off that warrants further investigation in future studies built upon this paradigm. Linear EMM predictions also suggest these different patterns of d’ scores, RT variability and commission errors that show more variation of scores in the ADHD group and are expected to continue with increased sample size (Figure 1).

### ADHD vs Control: Consistent d’ and RT-Variability Gaps (maybe change title name)

Despite statistical insignificance due to underpowered study design, the d’ gap (≈ 0.43) and SDRT gap (≈ 25 ms) remained present across every model. This finding is in line with the broader literature on the topic, in which increased intra-individual RT variability with lower d’ is a commonly replicated cognitive outcome in those with ADHD (Huang-Pollock et al., 2012; Kofler et al., 2013). In fact, Kofler et al., (2013) found an effect of RT variability among ADHD participants across 317 studies close to that of the present study (d ≈ 0.43), suggesting the magnitude of RT variability in the present sample is in accordance with a larger body of work.

### Brightness and Response Strategy

The data suggest that participants in the Full lighting conditions responded about 8% slower with fewer commission errors, which could indicate a shift to a more cautious or reserved response style. The strong speed-accuracy trade-off between the bright and dim conditions (r = -.51) was present in both the ADHD and control groups, which suggests that ADHD participants in this sample were able to adjust responses to environmental stimuli as well as the control group. Similarities in performance between the ADHD and control groups is a finding that contrasts with expected differences between these populations, and we propose that with increased sample size the expected differences should become more salient.

### Subtype Directions

Differences between the ADHD subtypes remained insignificant, but the directions of their observations fit with prior literature suggesting the subtypes present with differing cognitive profiles. For example, a study examining response style differences of children with ADHD found that Inattentive participants tended to have a slower “sluggish” cognitive tempo, rather than a quick impulsive response style characteristic of combined participants (Derefinko et al., 2008). When compared with inattentive participants, the combined participants in this sample had a faster average reaction time (suggesting the slower cognitive tempo expected of inattentive participants), more commission errors (more impulsive errors), and more variable responding.

With only 37 ADHD participants (18 inattentive; 19 combined), this study is underpowered to pick up even moderate effects of any of the observed outcomes, limiting the conclusions that can be inferred from the present findings.

### Light-Sensitive ADHD Participants

Self-reported light-sensitivity was much more prevalent in the ADHD group when compared with controls (45% vs 21%), a finding that replicates prior literature on ADHD and light sensitivity (Kooij & Bijlenga, 2014). Within the ADHD participants that reported light sensitivity (n = 17), slower and more variable reaction times with lower d’ were observed when compared to the non-light-sensitive ADHD participants. These effects did not differ based on the lighting manipulations, which suggests that light sensitivity may relate more to overall performance than performance under specific lighting conditions. This is an important finding as it provides further rationale for investigating the role of sensory processing in attentional deficits. Given that they perform worse overall when taking the differing lighting conditions into account, those in the ADHD group who report light sensitivity may have differing symptom presentation than those who don’t report light sensitivity.

One possible explanation for this finding comes from the aforementioned sensory gating hypothesis of ADHD (Micoulaud-Franchi et al., 2019). From a sensory-gating framework, the slower and more variable reaction times with lower d’ in ADHD participants who report light sensitivity could reflect difficulties in filtering unwanted sensory information (e.g., differing lighting conditions). Further, these difficulties may also affect the resource allocation capacity of the brain, suggesting that the brain’s attempt to inhibit environmental distractions competes with cognitive resources necessary for executive functioning, in support of findings that suggest those with atypical multisensory integration show increased ADHD symptom presentation (Panagiotidi et al., 2020). This finding could also reflect behavioural outcomes associated with increased rHPC and right IPL connectivity, which have been correlated with increased sensory processing sensitivity scores and attention deficit traits (Zhou et al., 2025), and may suggest the response patterns in the present study are brought on and/or worsened by amplified sensory processing.

### Limitations

The results of the present study are largely statistically insignificant, which was expected given the sample size. Confirmed by a power analysis conducted with simr in RStudio (Green & MacLeod, 2016; RStudio v. 4.5.1), the present study was largely underpowered to pick up even moderate effects, with approximately 85 participants required per group (total N ≈ 170) for 80% power to reliably detect group differences in d’ and SDRT, and even more to increase the power of subtype-level analyses.

There are several notable limitations in the present study. The sample size of n = 97 (n = 77 after exclusions) was the most notable limitation, resulting in a largely underpowered design that would only pick up on extremely large effects. There were also a limited number of hyperactive participants (n = 4), whose observations ended up excluded from the final sample due to automatic responding, making any exploratory findings largely nonapplicable to this population. Future iterations of this study should aim to collect more observations from individuals presenting with predominantly hyperactive symptoms to adequately examine the effects of light sensitivity within this subtype, ensuring any findings would be applicable to a larger proportion of the ADHD population. Furthermore, a predominantly female sample may represent both a strength and limitation. While the unequal sex distribution may limit generalizability, the increased representation of females is a notable strength as females are often underrepresented in ADHD literature. Given that the present study was conducted on members of the general population, future studies should also aim to replicate and analyze any findings within clinical populations. Additionally, an increased sample size would allow for a more robust comparison of the sexes on their performance and their presentations of light sensitivity and ADHD symptoms.

## Conclusion

The findings of the present study suggest that the role of light sensitivity in attentional performance warrants further investigation, and that an improved study design with more participants could yield results beyond the preliminary observations made in this design. Given the higher proportion of participants in the ADHD group who report light sensitivity and their differing performance, future studies built on this paradigm should aim to drastically increase the sample size to increase the statistical power to detect meaningful group differences between the control group and ADHD group, as well as between the different subtypes. Future studies could also incorporate recording and imaging techniques such as EEG or fMRI to examine potential differences in neural circuitry, neuroanatomy, or functional connectivity between groups as it relates to light sensitivity and performance on the task.

In all, the present work offers preliminary findings from a pilot study, that can be thought of as a feasibility trial for examining light sensitivity and ADHD traits in the general population and stresses the importance of discussing and examining sensory processing in ADHD symptomatology.

## Data Availability

All data produced in the present study are available upon reasonable request to the authors

## References

Acevedo, B., Aron, E., Pospos, S., & Jessen, D. (2018). The functional highly sensitive brain: A review of the brain circuits underlying sensory processing sensitivity and seemingly related disorders. Philosophical Transactions of the Royal Society B: Biological Sciences, 373(1744), 20170161. 10.1098/rstb.2017.0161

Alizadeh, S., Bridge, C. E., Judd, B. H., & Eapen, V. (2023). Home Indoor Environmental Quality and Attention Deficit Hyperactivity Disorder. Sustainability, 15(4), 2899. 10.3390/su15042899

American Psychiatric Association. (2022). Diagnostic and Statistical Manual of Mental Disorders (DSM-5-TR). American Psychiatric Association Publishing. 10.1176/appi.books.9780890425787

Bagheri, S., Good, J., & Alavi, H. S. (2024). Visual and acoustic discomfort: A comparative study of impacts on individuals with and without ADHD using electroencephalogram (EEG). Building and Environment, 264, 111881. 10.1016/j.buildenv.2024.111881

Barry, R. J., & Denniston, A. K. (2017). Photophobia. In A Dictionary of Ophthalmology. Oxford University Press. https://www.oxfordreference.com/display/10.1093/acref/9780191830099.001.0001/acref-9780191830099-e-436

Bates, D., Mächler, M., Bolker, B., & Walker, S. (2015). Fitting Linear Mixed-Effects Models Using **lme4**. Journal of Statistical Software, 67(1). 10.18637/jss.v067.i01

Bijlenga, D., Tjon-Ka-Jie, J. Y. M., Schuijers, F., & Kooij, J. J. S. (2017). Atypical sensory profiles as core features of adult ADHD, irrespective of autistic symptoms. European Psychiatry, 43, 51–57. 10.1016/j.eurpsy.2017.02.481

Bijlenga, D., van der Heijden, K. B., Breuk, M., van Someren, E. J. W., Lie, M. E. H., Boonstra, A. M., Swaab, H. J. T., & Kooij, J. J. S. (2013). Associations Between Sleep Characteristics, Seasonal Depressive Symptoms, Lifestyle, and ADHD Symptoms in Adults. Journal of Attention Disorders, 17(3), 261–275. 10.1177/1087054711428965

Castellanos, F. X., Sonuga-Barke, E. J. S., Scheres, A., Di Martino, A., Hyde, C., & Walters, J. R. (2005). Varieties of Attention-Deficit/Hyperactivity Disorder-Related Intra-Individual Variability. Biological Psychiatry, 57(11), 1416–1423. 10.1016/j.biopsych.2004.12.005

Castellanos, F. X., & Tannock, R. (2002). Neuroscience of attention-deficit/hyperactivity disorder: The search for endophenotypes. Nature Reviews Neuroscience, 3(8), 617–628. 10.1038/nrn896

Derefinko, K. J., Adams, Z. W., Milich, R., Fillmore, M. T., Lorch, E. P., & Lynam, D. R. (2008). Response Style Differences in the Inattentive and Combined Subtypes of Attention-Deficit/Hyperactivity Disorder. Journal of Abnormal Child Psychology, 36(5), 745–758. 10.1007/s10802-007-9207-3

Digre, K. B., & Brennan, K. C. (2012). Shedding Light on Photophobia. Journal of Neuro-Ophthalmology : The Official Journal of the North American Neuro-Ophthalmology Society, 32(1), 68–81. 10.1097/WNO.0b013e3182474548

Doukhi, D., Vignal, C., & Mawet, J. (2026). Beyond migraine: A narrative review of photophobia’s clinical spectrum. Revue Neurologique, 182(7), 578–589. 10.1016/j.neurol.2026.06.002

Fox, M. D., Snyder, A. Z., Vincent, J. L., Corbetta, M., Van Essen, D. C., & Raichle, M. E. (2005). The human brain is intrinsically organized into dynamic, anticorrelated functional networks. Proceedings of the National Academy of Sciences of the United States of America, 102(27), 9673–9678. 10.1073/pnas.0504136102

Green, P., & MacLeod, C. J. (2016). SIMR: An R package for power analysis of generalized linear mixed models by simulation. Methods in Ecology and Evolution, 7(4), 493–498. 10.1111/2041-210X.12504

Huang-Pollock, C. L., Karalunas, S. L., Tam, H., & Moore, A. N. (2012). Evaluating vigilance deficits in ADHD: A meta-analysis of CPT performance. Journal of Abnormal Psychology, 121(2), 360–371. 10.1037/a0027205

Kofler, M. J., Rapport, M. D., Sarver, D. E., Raiker, J. S., Orban, S. A., Friedman, L. M., & Kolomeyer, E. G. (2013). Reaction time variability in ADHD: A meta-analytic review of 319 studies. Clinical Psychology Review, 33(6), 795–811. 10.1016/j.cpr.2013.06.001

Kooij, J. J. S., & Bijlenga, D. (2014). High Prevalence of Self-Reported Photophobia in Adult ADHD. Frontiers in Neurology, 5. 10.3389/fneur.2014.00256

Kuznetsova, A., Brockhoff, P. B., & Christensen, R. H. B. (2017). **lmerTest** Package: Tests in Linear Mixed Effects Models. Journal of Statistical Software, 82(13). 10.18637/jss.v082.i13

Leth-Steensen, C., King Elbaz, Z., & Douglas, V. I. (2000). Mean response times, variability, and skew in the responding of ADHD children: A response time distributional approach. Acta Psychologica, 104(2), 167–190. 10.1016/S0001-6918(00)00019-6

Lynn, S. K., & Barrett, L. F. (2014). “UTILIZING” SIGNAL DETECTION THEORY. Psychological Science, 25(9), 1663–1673. 10.1177/0956797614541991

Micoulaud-Franchi, J.-A., Lopez, R., Cermolacce, M., Vaillant, F., Péri, P., Boyer, L., Richieri, R., Bioulac, S., Sagaspe, P., Philip, P., Vion-Dury, J., & Lancon, C. (2019). Sensory Gating Capacity and Attentional Function in Adults With ADHD: A Preliminary Neurophysiological and Neuropsychological Study. Journal of Attention Disorders, 23(10), 1199–1209. 10.1177/1087054716629716

Panagiotidi, M., Overton, P. G., & Stafford, T. (2017). Attention-Deficit Hyperactivity Disorder-Like Traits and Distractibility in the Visual Periphery. Perception, 46(6), 665–678. 10.1177/0301006616681313

Panagiotidi, M., Overton, P. G., & Stafford, T. (2020). The relationship between sensory processing sensitivity and attention deficit hyperactivity disorder traits: A spectrum approach. Psychiatry Research, 293, 113477. 10.1016/j.psychres.2020.113477

Reuter, M., Kirsch, P., & Hennig, J. (2006). Inferring candidate genes for Attention Deficit Hyperactivity Disorder (ADHD) assessed by the World Health Organization Adult ADHD Self-Report Scale (ASRS). Journal of Neural Transmission, 113(7), 929–938. 10.1007/s00702-005-0366-5

Robertson, I. H., Manly, T., Andrade, J., Baddeley, B. T., & Yiend, J. (1997). ‘Oops!’: Performance correlates of everyday attentional failures in traumatic brain injured and normal subjects. Neuropsychologia, 35(6), 747–758. 10.1016/S0028-3932(97)00015-8

Sonuga-Barke, E. J. S., & Castellanos, F. X. (2007). Spontaneous attentional fluctuations in impaired states and pathological conditions: A neurobiological hypothesis. Neuroscience & Biobehavioral Reviews, 31(7), 977–986. 10.1016/j.neubiorev.2007.02.005

Tian, L., Jiang, T., Liang, M., Zang, Y., He, Y., Sui, M., & Wang, Y. (2008). Enhanced resting-state brain activities in ADHD patients: A fMRI study. Brain and Development, 30(5), 342–348. 10.1016/j.braindev.2007.10.005

Verriotto, J. D., Gonzalez, A., Aguilar, M. C., Parel, J.-M. A., Feuer, W. J., Smith, A. R., & Lam, B. L. (2017). New Methods for Quantification of Visual Photosensitivity Threshold and Symptoms. Translational Vision Science & Technology, 6(4), 18. 10.1167/tvst.6.4.18

Zhou, L., Xu, T., & Feng, T. (2025). The hippocampus–IPL connectivity links to ADHD traits through sensory processing sensitivity. Cerebral Cortex, 35(3), bhaf063. 10.1093/cercor/bhaf063

